# Differential boosting of antibody responses to JN.1 lineage and BA.3.2 SARS-CoV-2 variants after immunization with the updated 2025-2026 COVID-19 vaccine

**DOI:** 10.64898/2026.12.19.26371026

**Authors:** Jacob Mischka, Reima Ramsamooj, Chloe Jones, Anass Abbad, Justin Iampietro, Keith Farrugia, Zain Khalil, Ashley Aracena, Yusuf Figueroa, Ana S. Gonzalez-Reiche, Jessica Nardulli, Mehul S. Suthar, Jacob W. Vander Velden, Philip Davidson, Tim Tibbitts, Charles Gleason, Komal Srivastava, Karla Therese L. Sy, Joshua Nealon, Emilia Mia Sordillo, Florian Krammer, Harm van Bakel, Viviana Simon

**Affiliations:** Department of Microbiology, Icahn School of Medicine at Mount Sinai, New York, USA; Center for Vaccine Research and Pandemic Preparedness, Icahn School of Medicine at Mount Sinai, New York, USA; Division of Infectious Diseases, Department of Medicine, Icahn School of Medicine at Mount Sinai, New York, USA; Department of Pathology and Laboratory Medicine, Icahn School of Medicine at Mount Sinai, New York, USA; Department of Genetics and Genomic Sciences, Icahn School of Medicine at Mount Sinai, New York, USA; The Global Health and Emerging Pathogen Institute, Icahn School of Medicine at Mount Sinai, New York, USA; Department of Artificial Intelligence and Human Health, Icahn School of Medicine at Mount Sinai, New York, USA; Icahn Genomics Institute, Icahn School of Medicine at Mount Sinai, New York, USA; Sanofi Vaccine, Waltham, Massachusetts, USA; Sanofi Vaccine, Cambridge, Massachusetts, USA; Center for Childhood Infections and Vaccines, Children’s Healthcare of Atlanta, Division of Infectious Diseases, Department of Pediatrics, Emory Vaccine, Center, Emory National Biomedical Research Center, Emory University School of Medicine, Atlanta, GA, USA; Ignaz Semmelweis Institute, Interuniversity Institute for Infection Research, Medical University of Vienna, Vienna, Austria; Ludwig Boltzmann Institute for Science Outreach and Pandemic Preparedness at the Medical University of Vienna, Vienna, Austria

**Author notes:** Shared senior authorships: Sordillo, van Bakel, Krammer and Simon.

**Keywords:** SARS-CoV-2, neutralizing antibodies, pseudotype neutralization, live-virus microneutralization, antigenic cartography, vaccine immunobridging

## Abstract

As severe acute respiratory syndrome coronavirus 2 (SARS-CoV-2) continues to evolve, it remains unclear how well updated vaccines protect against the newest circulating variants, particularly antigenically divergent ones like BA.3.2 that fall outside the currently dominant JN.1 lineage. Continued antigenic evolution within the JN.1 lineage, together with the divergent saltation variant BA.3.2, challenges the breadth of vaccine-elicited neutralizing immunity. Pseudotype and authentic-virus assays are both used to benchmark this immunity, but differ in sensitivity and dynamic range, complicating cross-study comparison.

Paired pre- and post-vaccination sera from 65 adults who received the updated 2025-2026 coronavirus disease 2019 (COVID-19) vaccines were tested against eight SARS-CoV-2 variants (ancestral B.1, XBB.1.5, JN.1, LP.8.1, NB.1.8.1, XFG.1.1, XFG, BA.3.2) using lentiviral pseudotype neutralization and multicycle live-virus microneutralization assays. Antigenic relationships were summarized by cartography and inter-assay agreement by hierarchical correlation analysis.

Vaccination boosted neutralizing titers against every variant in both assays. Fold-rises were smallest for ancestral B.1 (1.3-fold) and largest for antigenically distant JN.1 descendants (up to 8.6-fold for XFG). Absolute post-vaccination titers remained lowest against NB.1.8.1 and BA.3.2, which showed the most modest fold-increase (2.5-fold), consistent with reported antigenic distance.

The updated vaccines broadened neutralizing responses across JN.1 lineage variants but a gap to BA.3.2 persisted. The data with pseudotype and authentic-virus assays correlated well in most cases supporting use of either test platform for population-level immunobridging.

## Main Text

Since the emergence of the Omicron BA.2.86/JN.1 lineage, severe acute respiratory syndrome coronavirus 2 (SARS-CoV-2) has continued to diversify into a dense cloud of antigenically related sublineages—including JN.1 descendants such as LP.8.1, NB.1.8.1, and the recombinant XFG and XFG.1.1—that progressively erode neutralization elicited by prior infection and vaccination (1, 2). In parallel, the saltation variant BA.3.2, which carries a large constellation of thirty-nine spike substitutions relative to its BA.3 ancestor, has been flagged as antigenically distinct from the JN.1 family and as a candidate for substantial humoral escape (3, 4).

For the 2025–2026 season, updated coronavirus disease 2019 (COVID-19) vaccines were reformulated to a monovalent JN.1 lineage composition preferentially targeting the LP.8.1 spike, with the aim of more closely matching circulating viruses (4, 5). Whether this update meaningfully broadens neutralization activity against the most recent and most divergent variants—particularly NB.1.8.1, XFG and BA.3.2—remains an important question for vaccine policy and pandemic preparedness.

Neutralizing antibody titers represent widely accepted correlates of protection for SARS-CoV-2 (6), but the assays performed to measure these titers differ. Lentiviral or vesicular stomatitis virus (VSV)-based pseudotype neutralization tests are scalable, biosafety-level-2 (BSL-2) compatible, and highly sensitive, whereas authentic-virus microneutralization (MNT) assays measure inhibition of replication-competent virus and are often regarded as more physiologically representative when studying immune responses to respiratory viruses such as influenza virus and SARS-CoV-2. These platforms can differ in magnitude and dynamic range, which complicates the comparison of titers across laboratories and studies. Direct, head-to-head benchmarking using a shared human serum panel and SARS-CoV-2 variant set provides, therefore, valuable information for researchers planning on comparing functional antibody responses across testing platforms (7).

Here we compare neutralization of eight SARS-CoV-2 variants (ancestral [B.1], XBB.1.5, JN.1, LP.8.1, NB.1.8.1, XFG.1.1, XFG, BA.3.2) measured in parallel in two different laboratories by a pseudotype neutralization assay (pseudotype neutralization titer [PNT], location: Sanofi, Waltham, Massachusetts, USA) and a multicycle live-virus MNT assay (microneutralization, MNT, location: Icahn School of Medicine at Mount Sinai, New York, NY, USA) using paired sera collected before and after immunization with the LP8.1/JN.1 (2025-2026 season formulation) from 65 adult study participants (Supplemental Table and Supplemental Figure). We quantified the magnitude and breadth of vaccine boosting, mapped antigenic relationships before and after vaccination, and assessed the correlation of the two assays.

Updated vaccination increased the absolute geometric mean neutralizing titers (GMTs) against every variant tested in both the pseudotype (Fig. 1A) and live-virus (Fig. 1B) assays. In the pseudotype assay (Fig. 1A), GMTs rose from 1,374 to 1,827 for the ancestral B.1 variant (1.3×) and from 85 to 730 for XFG (8.6×) while in the live-virus assay (Fig. 1B), corresponding GMTs rose from 187 to 236 (ancestral: 1.3×) and from 23 to 122 (XFG: 5.2×).

**Figure 1:**
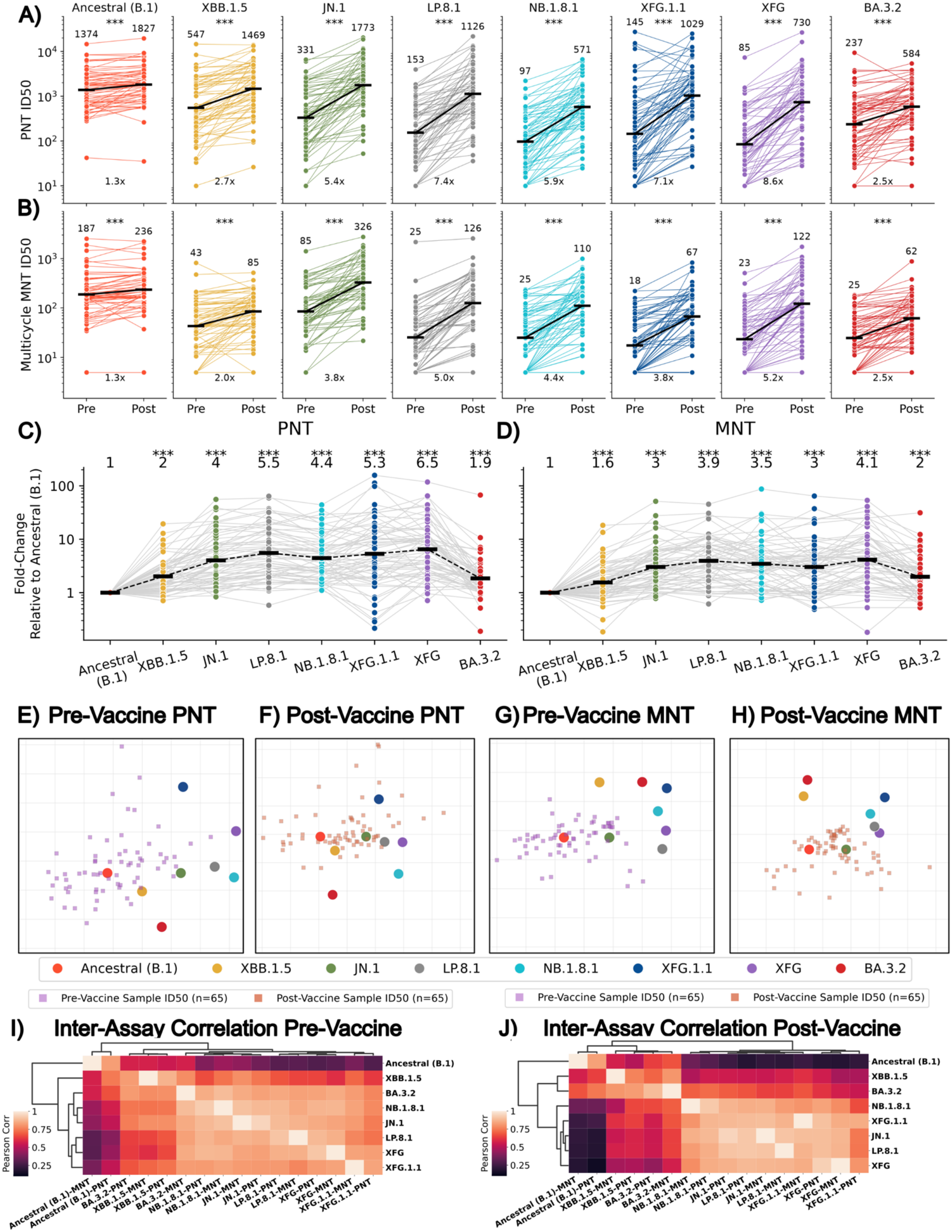
Serological responses to LP.8.1/JN.1 vaccination. (**A**) Paired pseudotype neutralization titers (PNT) and (**B**) multicycle live-virus microneutralization titers (MNT) against eight spikes, pre- versus post-vaccination; thin lines connect individual participants, the bold line links geometric means, and numbers above each column give the pre- and post-vaccination GMT with the fold-rise below. Titers below the limit of detection were assigned values of 5. (**C-D**) Fold-changes for PNT (C) and MNT (D) titers relative to the ancestral B.1 variant. Geometric means for each fold changes are shown by a horizontal line. The grey lines connect the values for the individual sera across the different variants tested. (**E–H**) Antigenic cartography of (**E**) pre-vaccination PNT, (**F**) post-vaccination PNT, (**G**) pre-vaccination MNT, and (**H**) post-vaccination MNT. The large colored circles denote viral variants and small squares denote individual sera. (n = 65 participants). (**I–J**) Hierarchically clustered inter-assay Pearson correlation matrices of (**E, G**) pre-vaccination and (**F, H**) post-vaccination titers. All statistical comparisons are Wilcoxon signed rank tests, Bonferroni-corrected within each assay, with thresholds at p < 0.05 (*), p < 0.01 (**), p < 0.001 (***).

The smallest fold-changes were observed for the ancestral B.1 isolate (1.3-fold in both assays, Fig 1 C, 1D), which retained high absolute titers throughout (Fig 1A, 1B). This pattern is consistent with strong pre-existing neutralization titers to ancestral spike which are already close to their ceiling and therefore can only be boosted minimally. By contrast, antigenically distant JN.1-descendant variants against which pre-vaccine titers were lowest showed the largest fold-changes. In the pseudotype entry assay, vaccination increased titers by 8.6-fold (XFG), 7.4-fold (LP.8.1), 7.1-fold (XFG.1.1), 5.9-fold (NB.1.8.1), and 5.4-fold (JN.1), respectively. The multicycle neutralization assay results mostly reflected this rank ordering with compressed magnitudes (XFG: 5.2-fold; LP.8.1: 5.0-fold; NB.1.8.1: 4.4-fold; JN.1 and XFG.1.1: 3.8-fold). The inverse relationship between pre-vaccine titers and fold-change points to back-boosting of cross-reactive memory combined with recruitment of variant-directed responses post-vaccination.

Of note, larger fold-rises did not translate into uniform post-vaccination breadth. Despite a 5.9-fold pseudotype increase, NB.1.8.1 retained the lowest post-vaccination pseudotype GMT among the JN.1-lineage variants (GMT: 571). This was however not the case in the multicycle neutralization assay where absolute neutralization titers against NB.1.8.1 post-vaccination reached relatively high titer (GMT 110, Figure 1B). Another case for which the correlation between pseudotype and multicycle titers was less strong was XFG.1.1, where a 7.1-fold induction was observed in the pseudotype assay while a 3.8-fold induction was achieved in the multicycle assay (Fig. 1C and 1D).

The divergent BA.3.2 variant behaved differently from the other contemporary variants. Although its baseline titers were not the lowest of the panel (pseudotype GMT 237; live-virus GMT 25), it showed the lowest boosting of any contemporary variant (2.5-fold in both assays, Fig. 1C, 1D) and one of the lowest post-vaccination GMTs (pseudotype 584; live-virus 62). The combination of limited boosting and low post-vaccination titer is consistent with the reported antigenic distinctness and broad neutralization resistance of BA.3.2 (8).

The two platforms agreed closely in the direction and rank order of responses (Fig. 1I and Fig 1J). In both assays the neutralizing antibody responses to every variant were boosted, with the least response observed to the ancestral and BA.3.2 variants, and the largest gains observed in responses to the JN.1 descendant variants. Quantitatively, however, the assays were not interchangeable. Pseudotype GMTs were systematically higher than live-virus GMTs across antigens and timepoints, and pseudotype fold-rises tended to exceed the corresponding live-virus fold-rises (e.g., XFG 8.6-fold vs 5.2-fold; LP.8.1 7.4-fold vs 5.0-fold). These differences may reflect the greater sensitivity and wider dynamic range of the pseudotype platform as well as the fundamentally different assays setups. Sequence differences between the live-virus and pseudotype LP.8.1 spikes, including the R682W substitution near the S1/S2 cleavage site, may also contribute to assay-specific differences in neutralization titers.

Antigenic maps are used to assess immune relationships (9) and we generated these analyses separately for each assay and vaccination state (Figure 1E–H). The cartography showed broad dispersion of sera relative to the viral variant positions before vaccination (pseudotype, Fig. 1E; live-virus, Figure 1G). After vaccination, sera shifted closer to the variant cluster, and the maps became more compact (Fig. 1F, 1H), consistent with a broader, more uniform neutralizing response. Because each antigenic map was computed separately, the reduced post-vaccination spread reflects smaller fold-differences in titer across variants rather than a change in their intrinsic antigenic relationships.

Hierarchically clustered correlation matrices of pseudotype and live-virus titers (Fig. 1I–J) showed positive inter-assay correlation for both before and after vaccination states. Correlations were generally stronger and more uniform after vaccination (Fig. 1J) than before (Fig. 1I), and the clustering separated the ancestral/XBB.1.5 variants from the JN.1 descendant group, mirroring their antigenic relationships (Fig. 1 H-G).

In paired sera tested head-to-head on two testing platforms, the updated COVID-19 vaccine (2025/2026 formulations) boosted antibody responses against all eight SARS-CoV-2 variants evaluated, with the largest relative gains against the antigenically distant JN.1 descendant variants that were least well neutralized at baseline. This pattern of small fold-rises where titers were already high (ancestral) and large fold-rises where they were low reflects the combined influence of pre-existing cross-reactive antibody titers and the recruitment of variant-directed responses. It is consistent with the broadening expected from a JN.1 lineage updated vaccine (1).

We noted that BA.3.2 remained comparatively poorly neutralized after vaccination. The limited boosting of BA.3.2 (PNT: 2.5×, MNT 2.5×) despite the antigenic LP.8.1 update to the mRNA vaccine aligns with reports that this saltation variant is antigenically separate from the JN.1 family and resistant to several broadly neutralizing antibody classes (2). While BA.3.2 lineage infections have declined globally as of November 2026, this gap in neutralization activity could have implications for vaccine-conferred protection if novel related lineages emerge and warrants continued antigenic surveillance.

The two assays (entry versus multi-cycle) delivered correlating conclusions but distinct absolute titers. Pseudotype titers were uniformly higher and showed larger fold-rises than live-virus titers, underscoring that absolute neutralization values are platform-dependent and cannot be transferred directly between assays or laboratories. The agreement in rank order and direction and the strong correlation between assays support the use of either platform for immunobridging, if comparisons are made within a consistent assay and, ideally, anchored to a shared standard.

Our study has a few limitations worth mentioning. First, the pseudotype and live-virus assays differ in target cells, fundamental assays setup and readout, which may contribute to the systematic magnitude differences observed. Second, the cross-sectional pre-/post vaccine sampling cannot resolve the durability of the vaccine responses.

Taken together, the 2025-2026 COVID-19 vaccine formulations broadened neutralizing antibody responses across circulating JN.1 lineage SARS-CoV-2 variants. Pseudotype and authentic-virus assays yielded comparable qualitative conclusions despite non-interchangeable absolute titers, supporting the pragmatic use of either platform for immunobridging while reinforcing the need for standardized reporting and continued antigenic surveillance of emerging saltation variants.

## Materials and Methods

### Study population and samples

Paired sera from 65 participants enrolled in observational biobanking research studies were collected before and after immunization with the updated 2025–2026 LP.8.1-adapted monovalent mRNA or the JN.1 protein-based COVID-19 vaccine. The median age of the participants at the time of vaccination was 36 years [range: 23-81 years], 66% of the participants were female at birth, 62% White, 77% not Hispanic or Latino. Fifty-eight percent of the participants received Pfizer, 35% received Moderna and 5% received Novavax. Three out of 23 Moderna vaccinees received the mNEXSPIKE formulation. Thirty-seven percent of the participants received simultaneous COVID-19 and influenza vaccine. The 65 pre-vaccine sera were collected a median of 14 days prior to immunization (range -95 to 0 days, 1^st^ quartile -35, 3^rd^ quartile -4), while the 65 post-vaccine sera were collected 31 days after immunization (range: 19–72 days, 1^st^ quartile 29, 3^rd^ quartile 36).

All participants had received COVID-19 vaccines in prior seasons and the total number of vaccines per participant inclusive of the latest 2025-2026 season ranged from two to 11 vaccinations. Fourteen percent received between two and four COVID-19 vaccines, 22% received five, 23% received six, 29% received seven and 12% received between eight and eleven vaccine doses (see Supplemental Table 1). 27 of the 65 participants (42%) reported no documented SARS-CoV-2 infection. Thirty-two percent reported one infection, 18% reported two infections and 8% reported three infections. Of the 38 participants with at least one SARS-CoV-2 infection, six were infected before the primary immunization regimen while 26 reported breakthrough infection (see Supplemental Table 1).

**TABLE 1:** Demographics of the cohort.

| **Participants (n=65)** |  |
|---|---|
| **Age** |  |
| **Median [Range]** | 36 [23–81] |
| **Age Bins** |  |
| **18–24** | 5 (8%) |
| **25–29** | 9 (14%) |
| **30–34** | 15 (23%) |
| **35–39** | 9 (14%) |
| **40–44** | 6 (9%) |
| **45–49** | 4 (6%) |
| **50–59** | 5 (8%) |
| **60–64** | 7 (11%) |
| **65+** | 5 (8%) |
| **Sex at Birth** |  |
| **Female** | 43 (66%) |
| **Male** | 22 (34%) |
| **Race (self-reported)** |  |
| **Asian** | 10 (15%) |
| **White** | 40 (62%) |
| **More Than One Race** | 9 (14%) |
| **Other** | 6 (9%) |
| **Ethnicity (self-reported)** |  |
| **Hispanic or Latino** | 10 (15%) |
| **Not Hispanic or Latino** | 50 (77%) |
| **Not Reported** | 5 (8%) |
| **Vaccine Class** |  |
| **COVID-19 Only** | 41 (63%) |
| **Simultaneous Flu & COVID-19** | 24 (37%) |
| **COVID-19 Vaccine Manufacturer** |  |
| **Pfizer** | 38 (58%) |
| **Moderna** | 23 (35%) |
| **Novavax** | 3 (5%) |
| **Not Reported** | 1 (2%) |
| **Trade Name** |  |
| **COMIRNATY** (Pfizer Inc.) | 38 (59%) |
| **Spikevax** (Moderna, Inc.) | 20 (30%) |
| **mNEXSPIKE** (Moderna, Inc) | 3 (5%) |
| **NUVAXOVID** (Novavax, Inc.) | 3 (5%) |
| **Not Reported** | 1 (2%) |
| **Number of COVID-19 Vaccine Doses**<br>*(Inclusive of 2025-2026 Vaccine)* |  |
| **2–4** | 9 (14%) |
| **5** | 14 (22%) |
| **6** | 15 (23%) |
| **7** | 19 (29%) |
| **8–11** | 8 (12%) |
| **Reported SARS-CoV-2 Infections** |  |
| **0** | 27 (42%) |
| **1** | 21 (32%) |
| **2** | 12 (18%) |
| **3** | 5 (8%) |

The study was approved by the Program for the Protection of Human Subjects at the Icahn School of Medicine at Mount Sinai and all participants provided informed consent for the studies (STUDY-16-01215 and STUDY-16-01199).

### SARS-CoV-2 variant panel

Eight SARS-CoV-2 variants were evaluated. For the MNT assays replication competent primary field isolates were used. Isolate BA.3.2 (GISAID ID: EPI_ISL_20054259) was provided by Dr. S. Suthar while the other seven isolates were sourced through the Mount Sinai Pathogen Surveillance Program: hCoV-19/USA/NY-PV08426/2020 (ancestral reference, B.1, GISAID ID: EPI_ISL_421384), hCoV-19/USA/NY-MSHSPSP-PV76648/2022 (XBB.1.5, GISAID ID: EPI_ISL_17617932), hCoV-19/USA/NY-CRIP-PV96507/2023 (JN.1, GISAID ID: EPI_ISL_19177439), (LP.8.1, GISAID ID: EPI_ISL_20498789), hCoV-19/USA/NY-MSHSPSP-PV304422/2025 (NB.1.8.1,, hCoV-19/USA/NY-MSHSPSP-PV312831/2026 (XFG.1.1, GISAID ID: EPI_ISL_20498790), hCoV-19/USA/NY-MSHSPSP-PV304451/2025 (XFG, GISAID ID: EPI_ISL_20049162). At the time of drafting this manuscript, the virus isolate hCoV-19/USA/NY-MSHSPSP-PV302844_P2/2025 (GISAID ID EPI_ISL_20049148), which we used to represent LP.8.1, was re-classified as NY.16, a descendant of LP.8.1. Relative to the LP.8.1 spike sequence used in the pseudotype assay, this isolate contains four additional spike substitutions (H146Y, K440R, N679R, and R682W).

### Generation of SARS-CoV-2 Spike-Pseudotyped Lentiviral Particles

For each variant, human codon-optimized SARS-CoV-2 spike sequences containing a C-terminal truncation of the last 19 amino acids (Δ19) were cloned into the pcDNA3.4 expression vector. Lentiviral pseudoviruses were produced by transient transfection of Lenti-X cells (Takara Bio) with plasmids encoding the spike protein, HIV-1 Gag/Pol packaging components, and a lentiviral transfer vector carrying a luciferase reporter gene, as described previously (10). Cell culture supernatants containing pseudovirus particles were harvested 48 h post-transfection, clarified by low-speed centrifugation and filtration (0.45 μm), aliquoted, and stored at -80°C until use. Pseudovirus infectivity was quantified in HEK293T-ACE2-TMPRSS2 expressing target cells by measuring luciferase activity following transduction.

### Single cycle PNT tested at Sanofi in Waltham MA

All incubations were performed at 37°C, 5% CO_2_. ACE2/TMPRSS2 expressing HEK293T cells were seeded at 1.75 x 10^4^ viable cells in 50 µL of assay medium per well into opaque, white-walled 96-well cell culture plates and incubated overnight. Heat-inactivated sera were serially diluted 3-fold from a starting dilution of 1:10 and incubated for 1 h with an equal volume of pseudovirus. Pseudovirus/serum mixture was then added to the prepared cells and incubated for 3 days. Luminescence was measured on a Cytation™ 7 plate reader after a 30-min incubation with Promega Steady-Glo^®^ Reagent. The 50% pseudotype neutralization titer (PNT) was calculated as the reciprocal serum dilution reducing reporter signal by 50% relative to virus-only controls, fit by 4-parameter logistic regression.

### Multicycle MNT with replication competent field isolates tested at Icahn School of Medicine at Mount Sinai in New York, NY

Replication competent SARS-CoV-2 isolates representative for each of the eight variants selected were propagated in Vero-ACE-TMPRSS2 cells under BSL-2+ containment as described previously (11). Briefly, a three-fold serially diluted sera at a starting dilution of 1:10 were incubated with 10,000 infectious units of virus and added to Vero-TMPRSS2 target-cell monolayers. Serum and virus mixture were incubated on cells at 37°C and 5% CO_2_ for 48h before readout by nucleoprotein immunostaining. The 50% inhibitory dilution (ID50) was determined by 1-parameter logistic curve fitting after normalizing by per-plate positive and negative control wells using the curve_fit function in SciPy with a fixed Hill coefficient of 3.

### Antigenic cartography and inter-assay analysis

Antigenic maps were generated from per-serum titer tables for each assay and vaccination state using antigenic cartography (1, 12), positioning antigens and sera in a two-dimensional space in which one antigenic unit corresponds to a two-fold difference in titer. Inter-assay agreement was assessed by computing pairwise Pearson correlations between log-transformed titers across antigen–assay combinations, with rows and columns ordered by hierarchical clustering using complete linkage with optimal leaf ordering.

### Statistical analysis

Titers were log-transformed for analysis and summarized as geometric mean titers (GMTs). Paired pre- versus post-vaccination comparisons used Wilcoxon signed-rank tests and fold-changes were calculated as the ratio of post- to pre-vaccination GMTs. Sera yielding no neutralizing antibody response were assigned a value of half-maximum the limit of detection (LOD) of 10.

We defined low, medium and high responses based on the fold-change between pre-vaccination titers and post-vaccination titers (low: less than 1.9-fold; modest: 2-3.9-fold: high: >4-fold).

Statistical analyses including MNT ID50 calculation, pairwise testing, Pearson correlation calculation, and hierarchical clustering were performed in Python (v3.14.0) using SciPy (v1.16.3). PNT ID50 calculation was performed in GraphPad Prism^®^ 10 (GraphPad Software, Boston, MA, USA). Antigenic cartography was performed in R (v 4.3.3) using Racmacs (v 1.2.9).

All statistical comparisons represent Wilcoxon signed rank tests, Bonferroni-corrected within each assay, with thresholds at p < 0.05 (*), p < 0.01 (**), p < 0.001 (***).

## Data Availability

All data produced in the present study are available upon reasonable request to the authors

## Declaration of interests

The Icahn School of Medicine at Mount Sinai (ISMMS) has filed patent applications relating to SARS-CoV-2 serological assays, NDV-based SARS-CoV-2 vaccines, influenza virus vaccines and influenza virus therapeutics which list FK as co-inventor and FK has received royalty payments from some of these patents. ISMMS has a spin off a company, Castlevax, to develop SARS-CoV-2 vaccines. VS is listed on the patent for the SARS-CoV-2 serological assay. FK is co-founder and scientific advisory board member of Castlevax. FK has consulted for Merck, GSK, Sanofi, Gritstone, Avimex, Curevac, Seqirus and Pfizer and is currently consulting for 3rd Rock Ventures. JI, PD, TT, KTLS, and JN are Sanofi employees and may hold stocks/share in the company.

The Krammer laboratory is collaborating with Dynavax on influenza vaccine development, with Merck on reagent development and with Pfizer on analysis of influenza vaccine immune responses. The Simon, Krammer, Sordillo and van Bakel laboratories collaborate with Sanofi on SARS-CoV-2 vaccine strain selection.

## Acknowledgements

We thank all the study participants for their generous support of our research programs. This collaborative study was funded by Sanofi as well as through institutional support from the Mount Sinai Center for Vaccine Research and Pandemic Preparedness.

## Supplemental Figure

**Figure S1:**
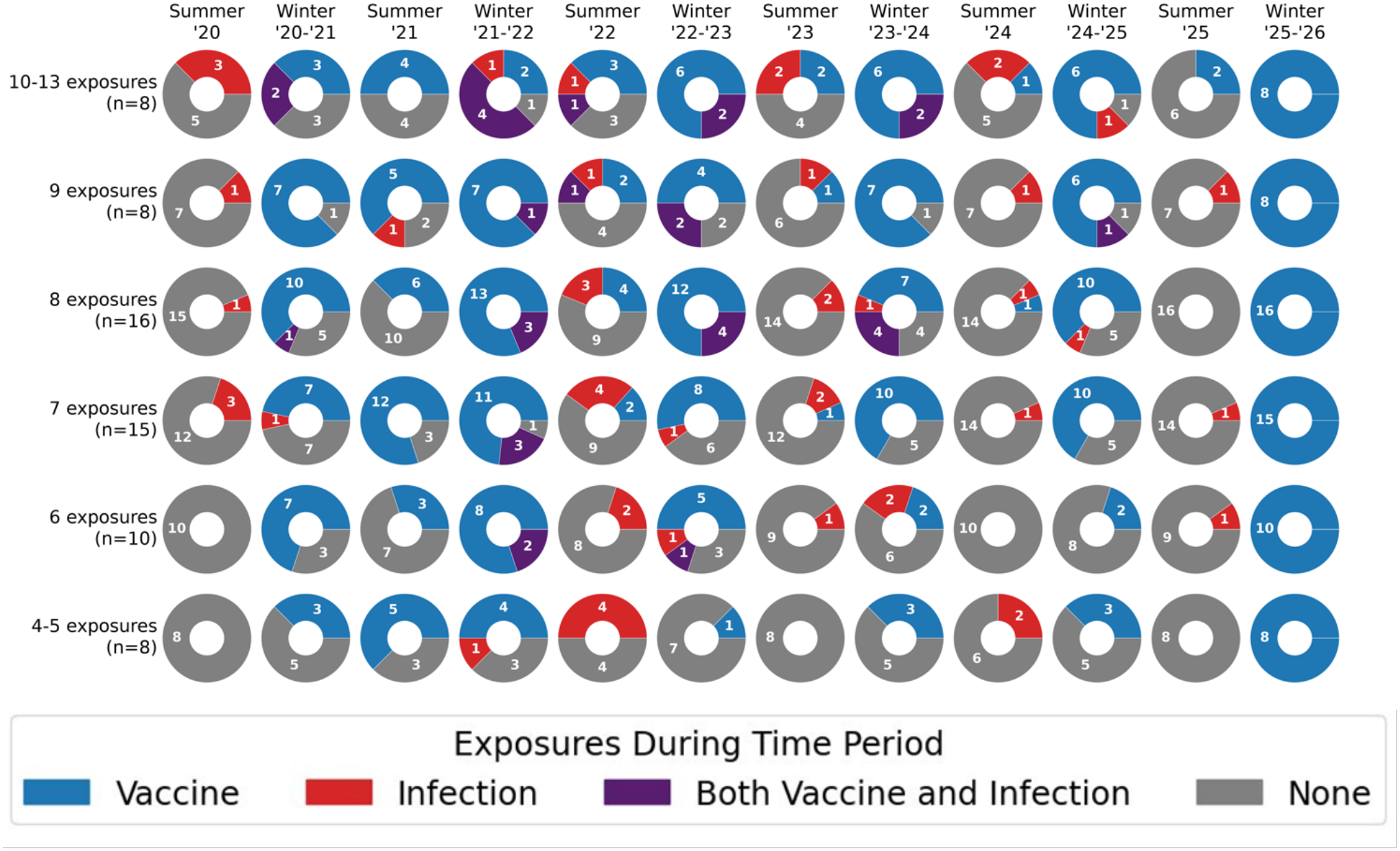
SARS-CoV-2 immune histories for the 65 participants, with participants grouped by total numbers of SARS-CoV-2 exposures (vaccinations + infection; between 4 and 13, rows) and exposures in 6-month bins (columns). Blue represents participants who received a COVID vaccine in a given time period, red participants reported COVID-19, and purple shows the participants who had both a SARS-CoV-2 vaccine and a SARS-CoV-2 infection within the same 6-month span.

